# Hepatitis C virus (HCV) testing and outcomes among children born to women with opioid use disorder and HCV infection during pregnancy

**DOI:** 10.64898/2026.12.03.26369576

**Authors:** Suzanne M. Newton, Kathryn Miele, Kate R. Woodworth, Lindsey Sizemore, Talia Pindyck, Adelola Ajayi, Marcela C. Smid, Julie H. Shakib, Tanner Wright, Anthony M. Kendle, Neil S. Seligman, Diane Morse, Hellen Ko, Pilar M. Sanjuan, Elisha M. Wachman, Michelle L. Stransky, Kristen Benninger, Kara M. Rood, Michelle L. Henninger, Van T. Tong, Shin Y. Kim

## Abstract

This study describes the frequency of hepatitis C virus (HCV) testing and outcomes among children born to women with HCV infection and opioid use disorder during pregnancy at seven sites. One third of these children were untested for HCV infection by 36 months of age, with substantial variation across sites.

**SUMMARY:** One third of children born to women with HCV infection and opioid use disorder during pregnancy were untested for HCV infection by 36 months. Identifying children with perinatal HCV infection might facilitate treatment and prevent lifelong complications and early mortality.

## Introduction

Incidence of hepatitis C virus (HCV) infection among reproductive-aged women has increased over the past decade alongside the opioid crisis^1^. HCV can be transmitted during pregnancy and might be associated with adverse birth outcomes; however, these associations are difficult to differentiate from co-occurring factors, including opioid use disorder (OUD)^1^. HCV viremia is associated with perinatal transmission^2^; substance use and injection drug use (IDU) during pregnancy might also be associated^3^, although larger and more contemporary studies are needed. Children with perinatal HCV infection can develop potentially severe early liver and extra-hepatic complications, including liver failure and type 2 diabetes^4^. Early detection of HCV infection in children might facilitate effective management and treatment, approved beginning at 36 months of age, to prevent lifelong complications and early mortality.

In 2023, the Centers for Disease Control and Prevention released recommendations for testing children perinatally exposed to HCV infection^5^. All perinatally exposed children should receive a nucleic acid test (NAT) for HCV RNA at 2-6 months. Children aged 7-17 months not previously tested should receive a NAT for HCV RNA; those >=18 months should receive an antibody to HCV (anti-HCV) test with reflex to NAT for HCV RNA. Prior to 2023, two-step testing at 18 months with an anti-HCV test with reflex to NAT for HCV RNA when antibody was positive was recommended for all children perinatally exposed to HCV, but studies have reported low frequency of testing at 18 months^6, 7^.

Using data from the MATernaL and Infant Clinical NetworK (MAT-LINK)^8^ on women with a diagnosis of OUD during pregnancy, we 1) describe the population characteristics and birth outcomes of children born to women with HCV infection during pregnancy and 2) compare characteristics and birth outcomes among children tested for HCV infection by 36 months of age with those untested.

## Methods

Seven U.S. clinical sites participating in MAT-LINK identified women with a diagnosis of OUD during pregnancy with a live birth January 1, 2014-August 31, 2021, and collected maternal and child information through six years of age from electronic health records (EHRs)^8^.

The study population included children who had current (positive NAT for HCV RNA) or probable (positive anti-HCV test in the absence of NAT for HCV RNA) HCV infection^5^ or an International Classification of Diseases, 10^th^ Revision, Clinical Modification code for HCV infection (B17.1, B18.2, B19.2) during pregnancy or through 14 days postpartum as determined by a previous study^9^. We excluded children who did not have any recorded data after date of birth.

Testing for perinatal HCV infection was determined by laboratory results and Current Procedural Terminology (CPT®) or Healthcare Common Procedure Coding System (HCPCS) codes reported to MAT-LINK (80074, 86803, 86804, 87520, 87521, 87522, 87902, G0472). If a CPT® or HCPCS billing code was reported but there were no laboratory results available, the child was considered tested with HCV infection status unknown. HCV infection was determined by a positive age-appropriate test (NAT for HCV RNA at 2-36 months of age or anti-HCV test at 18-36 months of age)^5^. Children with only negative age-appropriate tests were considered uninfected. A child was determined as tested earlier than recommended with unknown HCV infection status if they only had testing at <2 months or an anti-HCV test at <18 months.

We estimated the cumulative probability of a documented HCV test by 36 months of age using the Kaplan Meier method, with time measured in months from birth to the first documented test for HCV infection. Children without a documented test were censored at the date of their last healthcare interaction. Maternal and child characteristics were also compared using Log-Rank χ^2^ tests. We conducted a sensitivity analysis by restricting our sample to children with follow-up data through 36 months of age, ensuring each child had sufficient time to be tested for HCV infection. Among children born to women with current HCV infection, a supplementary analysis shows maternal and child characteristics stratified by child’s HCV infection status.

This activity was reviewed bv the Centers for Disease Control and Prevention and conducted consistent with applicable federal law and center policy (45 CFR part 46.102.l.2; 21 CFR part 56; 42 USC §241.d; 5 USC §552a; 44 USC §3501 et seq).

## Results

There were 4,436 children of women with OUD during pregnancy born January 1, 2014-August 31, 2021 (Figure). Among these, 1,679 (37.8%) were born to a woman with current (n=1,563) or probable (n=116) HCV infection during pregnancy through two weeks postpartum. The majority (87.0%) had follow-up information after date of birth.

The cumulative probability of children tested for HCV infection by 36 months was 64.9%, with proportions varying across sites (24.1%-94.5%) (Supplementary figure). Among the 717 children who were tested for HCV infection by 36 months of age, initial testing occurred at <18 months for the majority (n=578, 80.6%), including 84 (14.5%) children who were tested earlier than recommended (Figure).

Testing was reported by a CPT® code for 10 children (1.4%) who had no lab results in the record to indicate HCV infection status.

Maternal characteristics including race, ethnicity, residence, intravenous opioid use, medication for opioid use disorder (MOUD), and HCV infection status, and child characteristics including birth year, neonatal intensive care unit (NICU) admission, neonatal opioid withdrawal syndrome (NOWS), subspecialist referral, and discharge in care of after birth hospitalization were associated with HCV testing (p<.05) (Table). After restricting to children who had follow-up data through 36 months of age (n=682/1,460; 46.7%), MOUD, birth year, and NOWS were no longer significant (Supplementary table 1). Among children born to women with current HCV infection (n=597), infection occurred in 26 (4.4%) (Supplementary table 2).

## Discussion

In this multicenter cohort of children born to women with OUD and current or probable HCV infection, almost two-thirds (64.9%) received HCV testing by 36 months of age; however, one-third remained untested. Testing varied substantially across sites; some testing might not have been documented in the available EHRs and therefore not reported to MAT-LINK, or some children with a referral for testing may not have followed-up. We observed a testing proportion higher than the 25%-50% from previous studies of children with perinatal HCV exposure^6, 7^. Nevertheless, the proportion of untested children and the marked variability across sites demonstrate persistent gaps in identifying perinatally acquired HCV infection.

Race and ethnicity were associated with HCV testing, although these findings likely reflect a combination of differences in site demographics and testing rates rather than a true association. Children born to women with urban residence were more likely to receive testing, potentially reflecting differences in access to pediatric care^10^. Maternal history of intravenous opioid use and discharge of the child to a non-biological caregiver were also associated with increased HCV testing. These findings might reflect appropriate risk-based testing, increased clinical contact through the foster care system, or both. Children who were referred to a subspecialist during follow-up were also more likely to be tested. While our data cannot explain these associations, findings suggest additional healthcare engagement or social-service interactions provided opportunities to complete HCV testing in children. Conversely, reliance on perceived risk or specialist referral might contribute to missed testing among children without these points of contact. These findings identify potential intervention points but also emphasize guidelines for routine testing of perinatally exposed children. Children without NICU admission were also more likely to be tested; while the reason for this is unclear, it is possible other clinical interventions were prioritized over testing for perinatal HCV infection in these children presenting with seemingly more severe complications.

The proportion of tested children with perinatally acquired HCV infection in our cohort was similar to a previous estimate of perinatal transmission (4.4% vs 6.0%)^11^. However, since a third of children in our cohort were not tested, the observed proportion might underestimate the true burden of HCV infection. Conflicting evidence exists whether women with IDU have a higher rate of HCV transmission than women without^3, 11^, underscoring the importance of testing all children born to women with HCV infection and OUD rather than relying on additional maternal or child risk factors.

Limitations of this study include 1) the large proportion of children who did not have follow-up data available through 36 months of age (53.3%) to ensure they had sufficient time to be tested; however, we utilized Kaplan-Meier to include these children in our study and account for their follow-up time in our denominator. Results remained similar when we ran a complete-case analysis with the exceptions of birth year, MOUD, and NOWS. Children born in later years within the study period had less follow-up reported, indicating possible delay in reporting data. Children born to women with MOUD or with NOWS represented high proportions of the group who did not have follow-up data through 36 months; within the complete-case analysis these children were just as likely to be tested for HCV infection. 2) The small number of children testing positive limits interpretability of any observed associations between studied characteristics and HCV infection status.

The strengths of this study include the use of a large network of healthcare systems with OUD care expertise to identify pregnant women with OUD and HCV infection and obtain follow-up data on their children over time using EHRs. Findings highlight the need for standardized, system-level approaches that make perinatal HCV testing routine and reduce reliance on perceived risk, referral, or healthcare contact. It is important to test children born to women with HCV infection in pregnancy following current recommendations for early testing to identify those infected before potential loss to follow-up, and facilitate treatment among those infected, at 36 months of age to prevent lifelong complications and early mortality.

## Data Availability

The data that support the findings of this study are available on request from the Research Data Center from the National Center for Health Statistics. The data are not publicly available due to privacy or ethical restrictions.

## ACKNOWLEDGEMENTS

The authors would like to thank our clinical site partners for all their hard work in providing these data.

## Funding/Support

This work was supported by the Office of the Secretary Patient-Centered Outcomes Research Trust Fund, under Interagency Agreement #750119PE90042.

## Conflicts of Interest Statement

The authors of this manuscript have no conflicts of interest to disclose.

## Disclaimer

The findings and conclusions in this report are those of the authors and do not necessarily represent the official position of the Centers for Disease Control and Prevention.

---

**Figure 1.**
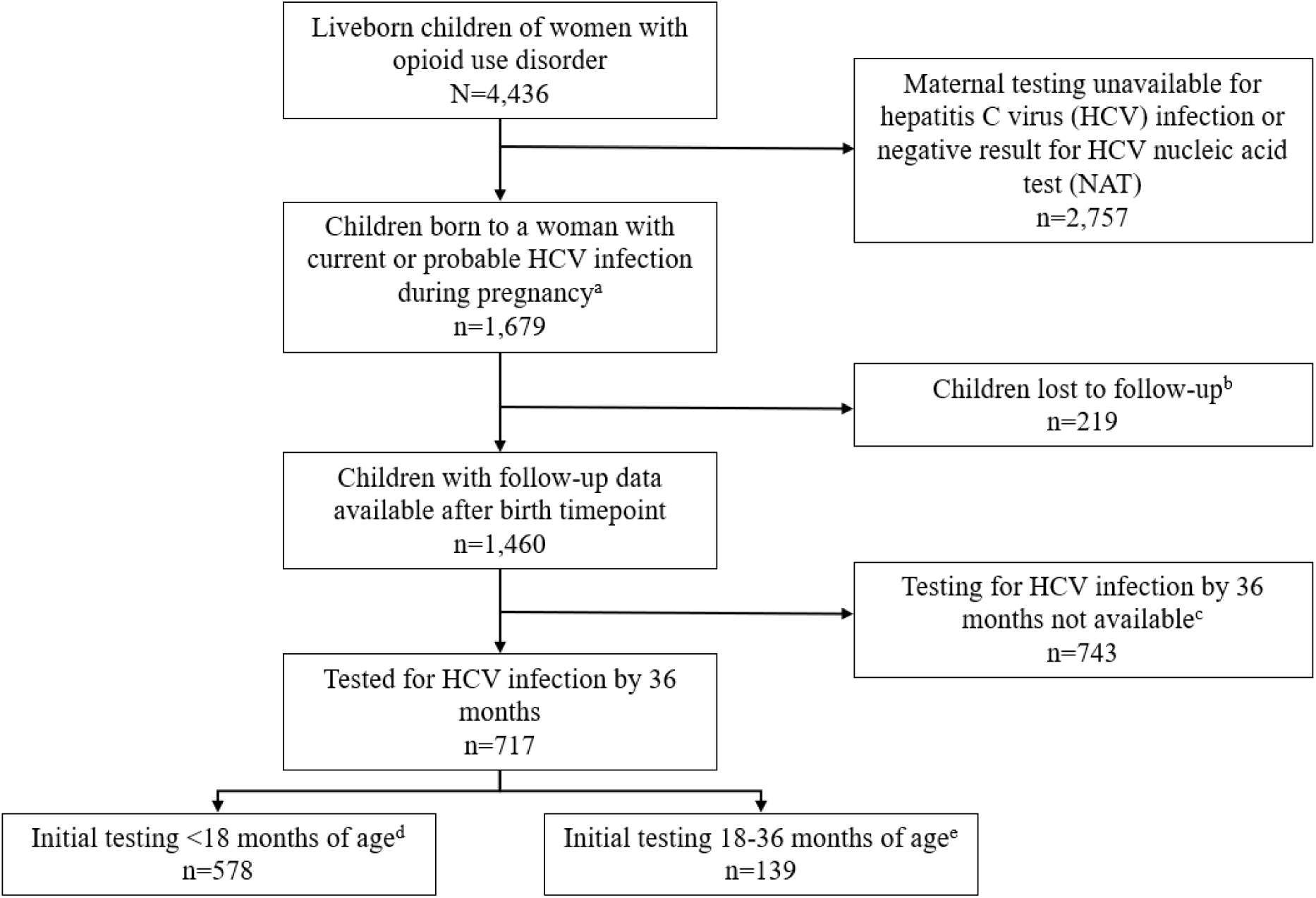
Hepatitis C virus (HCV) testing of children born to women with opioid use disorder and HCV infection during pregnancy – MATernaL and Infant Clinical NetworK (MAT-LINK), 2014-2021

**Table 1.** Demographic and clinical characteristics by testing for hepatitis C virus (HCV) infection of children born to women with opioid use disorder and current or probable HCV infection during pregnancy – MATernaL and Infant Clinical NetworK (MAT-LINK) (N=1,460)

|  | Total<br>N=1460 |  | Tested for HCV infection by 36 months of age<br>N=717 |  | No testing information available<br>N=743 |  | p-value<sup>a</sup> |
|  | n | % | n | % | n | % |  |
|---|---|---|---|---|---|---|---|
| **Maternal Characteristics** |  |  |  |  |  |  |  |
| **Age at delivery, in years** |  |  |  |  |  |  |  |
| <25 | 240 | 16.4 | 107 | 44.6 | 133 | 55.4 | 0.28 |
| 25-34 | 998 | 68.4 | 500 | 50.1 | 498 | 49.9 |  |
| >=35 | 222 | 15.2 | 110 | 49.5 | 112 | 50.5 |  |
| **Race** |  |  |  |  |  |  |  |
| Black or African American | 60 | 4.2 | 46 | 76.7 | 14 | 23.3 | **<.01** |
| White | 1283 | 89.7 | 631 | 49.2 | 652 | 50.8 |  |
| Other race<sup>b</sup> | 87 | 6.1 | 22 | 25.3 | 65 | 74.7 |  |
| *Missing* | *30* |  | *18* |  | *12* |  |  |
| **Ethnicity** |  |  |  |  |  |  |  |
| Hispanic/Latina | 368 | 25.6 | 116 | 31.5 | 252 | 68.5 | **<.01** |
| Non-Hispanic/Latina | 1071 | 74.4 | 596 | 55.6 | 475 | 44.4 |  |
| *Missing* | *21* |  | *5* |  | *16* |  |  |
| **Insurance status** |  |  |  |  |  |  |  |
| Public | 1293 | 88.6 | 643 | 49.7 | 650 | 50.3 | 0.16 |
| Private | 122 | 8.4 | 53 | 43.4 | 69 | 56.6 |  |
| None, Other<sup>c</sup>, Not reported | 45 | 3.1 | 21 | 46.7 | 24 | 53.3 |  |
| **Residence<sup>d</sup>** |  |  |  |  |  |  |  |
| Rural | 106 | 7.3 | 41 | 38.7 | 65 | 61.3 | **<.01** |
| Urban | 1343 | 92.7 | 673 | 50.1 | 670 | 49.9 |  |
| *Missing* | *11* |  | *3* |  | *8* |  |  |
| **Intravenous opioid use** |  |  |  |  |  |  |  |
| Yes | 1109 | 76.0 | 594 | 53.6 | 515 | 46.4 | **<.01** |
| No | 351 | 24.0 | 123 | 35.0 | 228 | 65.0 |  |
| **Medication for opioid use disorder at delivery** |  |  |  |  |  |  |  |
| Yes | 1212 | 83.0 | 573 | 47.3 | 639 | 52.7 | **0.04** |
| No | 248 | 17.0 | 144 | 58.1 | 104 | 41.9 |  |
| **Hepatitis C virus infection status** |  |  |  |  |  |  |  |
| Current<sup>e</sup> | 1363 | 93.4 | 688 | 50.5 | 675 | 49.5 | **<.01** |
| Probable | 97 | 6.6 | 29 | 29.9 | 68 | 70.1 |  |
| **Child Characteristics** |  |  |  |  |  |  |  |
| **Birth year** |  |  |  |  |  |  |  |
| 2014 | 181 | 12.4 | 91 | 50.3 | 90 | 49.7 | **0.01** |
| 2015 | 225 | 15.4 | 124 | 55.1 | 101 | 44.9 |  |
| 2016 | 217 | 14.9 | 120 | 55.3 | 97 | 44.7 |  |
| 2017 | 208 | 14.2 | 113 | 54.3 | 95 | 45.7 |  |
| 2018 | 202 | 13.8 | 96 | 47.5 | 106 | 52.5 |  |
| 2019 | 167 | 11.4 | 71 | 42.5 | 96 | 57.5 |  |
| 2020 | 176 | 12.1 | 62 | 35.2 | 114 | 64.8 |  |
| 2021 | 84 | 5.7 | 40 | 47.6 | 44 | 52.4 |  |
| **Sex** |  |  |  |  |  |  |  |
| Male | 745 | 51.2 | 369 | 49.5 | 376 | 50.5 | 0.55 |
| Female | 709 | 48.8 | 345 | 48.7 | 364 | 51.3 |  |
| *Missing* | *6* |  | *3* |  | *3* |  |  |
| **Small for gestational age<sup>f</sup>** |  |  |  |  |  |  |  |
| Yes | 378 | 26.6 | 179 | 47.4 | 199 | 52.6 | 0.64 |
| No | 1042 | 73.4 | 524 | 50.3 | 518 | 49.7 |  |
| *Missing* | *40* |  | *14* |  | *36* |  |  |
| **Gestational age at birth** |  |  |  |  |  |  |  |
| Term (≥37 weeks) | 1143 | 78.6 | 582 | 50.9 | 561 | 49.1 | 0.08 |
| Preterm (<37 weeks) | 312 | 21.4 | 133 | 42.6 | 179 | 57.4 |  |
| *Missing* | *5* |  | *2* |  | *3* |  |  |
| **Neonatal intensive care unit (NICU) admission** |  |  |  |  |  |  |  |
| Yes | 719 | 49.7 | 312 | 43.4 | 407 | 56.6 | **<.01** |
| No | 728 | 50.3 | 401 | 55.1 | 327 | 44.9 |  |
| *Missing* | *13* |  | *4* |  | *9* |  |  |
| **NICU admission among neonates 34 weeks or older (n=1,370)** |  |  |  |  |  |  |  |
| Yes | 636 | 46.8 | 280 | 44.0 | 356 | 56.0 | **<.01** |
| No | 722 | 53.2 | 397 | 55.0 | 325 | 45.0 |  |
| *Missing* | *12* |  | *3* |  | *9* |  |  |
| **Neonatal opioid withdrawal syndrome** |  |  |  |  |  |  |  |
| Yes | 1183 | 85.8 | 569 | 48.1 | 614 | 51.9 | **<.01** |
| No | 195 | 14.2 | 112 | 57.4 | 83 | 42.6 |  |
| *Missing* | *82* |  | *36* |  | *46* |  |  |
| **Referral to subspecialists<sup>g</sup>** |  |  |  |  |  |  |  |
| Yes | 935 | 64.0 | 554 | 59.3 | 381 | 40.7 | **<.01** |
| No | 525 | 36.0 | 163 | 31.0 | 362 | 69.0 |  |
| **Child discharged in care of from hospital** |  |  |  |  |  |  |  |
| Biological parent(s) | 1018 | 72.8 | 490 | 48.1 | 528 | 51.9 | **<.01** |
| Other<sup>h</sup> | 381 | 27.2 | 202 | 53.0 | 179 | 47.0 |  |
| *Missing* | *61* |  | *25* |  | *36* |  |  |

<sup>a</sup>P-values were calculated from Log-Rank χ<sup>2</sup> tests.
<sup>b</sup>Other race includes American Indian or Alaskan Native, multiracial and unspecified other race.
<sup>c</sup>Other insurance includes unspecified health insurance types.
<sup>d</sup>Residence was determined based on Rural-Urban Commuting Area designation.
<sup>e</sup>Current HCV infection was defined as a positive nucleic acid test (NAT) for HCV RNA or an International Classification of Diseases, 10th Revision, Clinical Modification code for HCV infection during pregnancy or through 14 days postpartum. Probable infection was defined as a positive anti-HCV laboratory test during pregnancy or through 14 days postpartum in the absence of a NAT for HCV RNA.
<sup>f</sup>Small for gestational age was based on 2009-2010 natality data which corrects for likely errors in gestational age. United States Birth Weight Reference Corrected For Implausible Gestational Age Estimates \| Pediatrics \| American Academy of Pediatrics.
<sup>g</sup>Specialists include: Audiologist, Developmental Specialist, Geneticist, Medical or Surgical Specialist, Neurologist, Occupational Therapist, Ophthalmologist, Pediatric Cardiologist, Pediatric Infectious Disease Specialist, Physical Therapist, Speech Language Pathologist, Dentist, Ears Nose and Throat Specialist, and Gastroenterologist.
<sup>h</sup>Child was discharged in care of: other relatives, adoptive parent(s), state/child protective services, foster care, family friend, or another hospital.

**Supplementary Figure 1.**
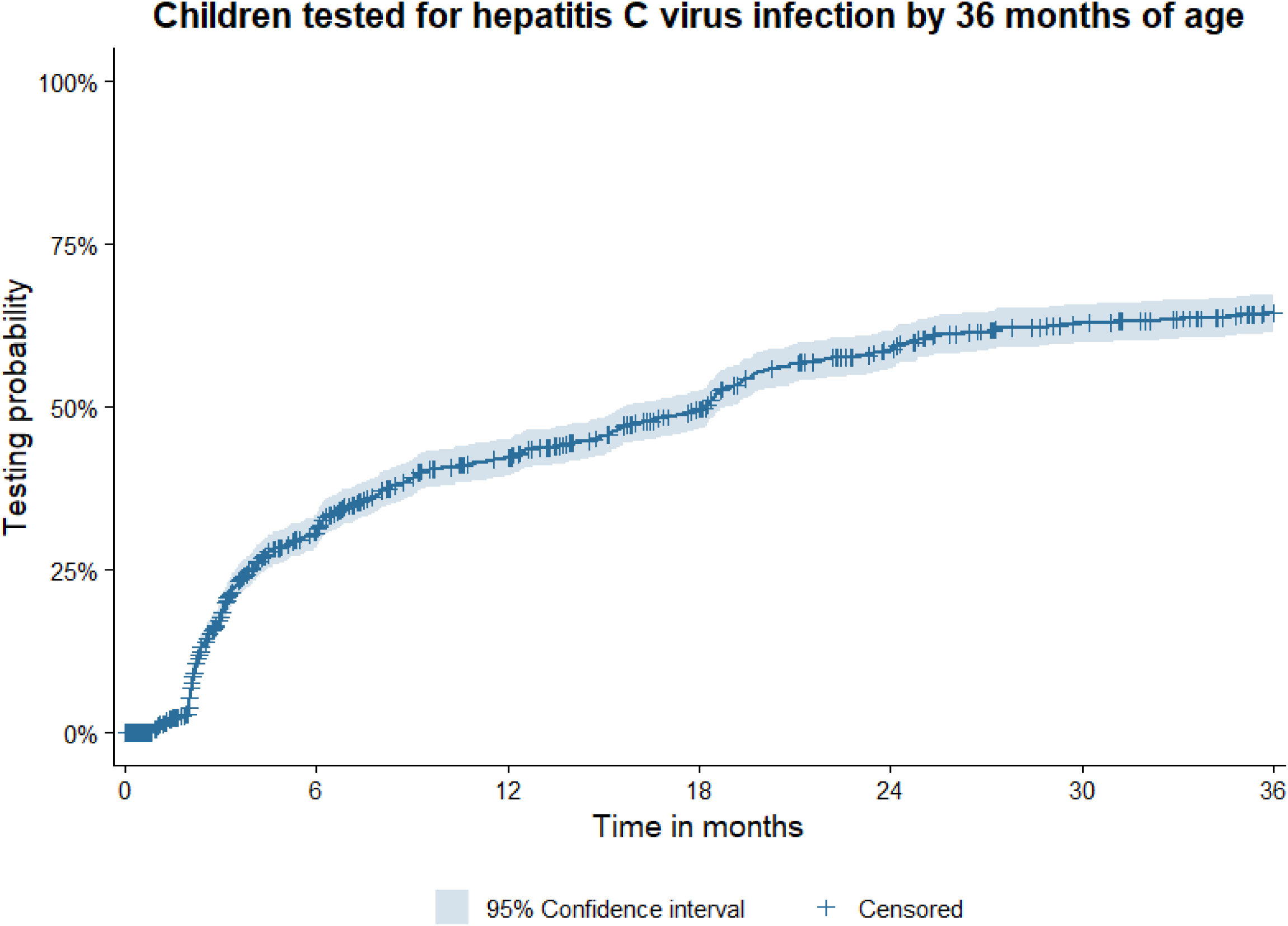
: Cumulative probability of children receiving a test for hepatitis C virus infection by 36 months of age, MATernaL and Infant Clinical NetworK (MAT-LINK) (N=1,460)

**Supplementary Table 1.** Demographic and clinical characteristics by testing for hepatitis C virus (HCV) infection of children born to women with opioid use disorder and current or probable HCV infection during pregnancy who had follow-up data available through 36 months of age – MATernaL and Infant Clinical NetworK (MAT-LINK) (N=682)

|  | Total |  | Tested for perinatal HCV infection by 36 months of age |  | No testing information available |  | p-value<sup>a</sup> |
|  | n | % | n | % | n | % |  |
|---|---|---|---|---|---|---|---|
|  | 682 | 100.0 | 423 | 62.0 | 259 | 38.0 |  |
| **Maternal Characteristics** |  |  |  |  |  |  |  |
| **Age at delivery, in years** |  |  |  |  |  |  |  |
| <25 | 121 | 17.7 | 71 | 58.7 | 50 | 41.3 | 0.68 |
| 25-34 | 456 | 66.9 | 285 | 62.5 | 171 | 37.5 |  |
| >=35 | 105 | 15.4 | 67 | 63.8 | 38 | 36.2 |  |
| **Race** |  |  |  |  |  |  |  |
| Black or African American | 35 | 5.2 | 29 | 82.9 | 6 | 17.1 | **<0.01** |
| White | 602 | 90.3 | 371 | 61.6 | 231 | 38.4 |  |
| Other race<sup>b</sup> | 30 | 4.5 | 14 | 46.7 | 16 | 53.3 |  |
| *Missing* | *15* |  | *9* |  | *6* |  |  |
| **Ethnicity** |  |  |  |  |  |  |  |
| Hispanic/Latina | 142 | 21.0 | 72 | 50.7 | 70 | 49.3 | **<0.01** |
| Non-Hispanic/Latina | 535 | 79.0 | 349 | 65.2 | 186 | 34.8 |  |
| *Missing* | *5* |  | *5* |  | *16* |  |  |
| **Insurance status** |  |  |  |  |  |  |  |
| Public | 602 | 88.3 | 380 | 63.1 | 222 | 36.9 | 0.27 |
| Private | 71 | 10.4 | 38 | 53.5 | 33 | 46.5 |  |
| None, Other<sup>c</sup>, Not reported | 9 | 1.3 | 5 | 55.6 | 4 | 44.4 |  |
| **Residence<sup>d</sup>** |  |  |  |  |  |  |  |
| Rural | 62 | 9.1 | 29 | 46.8 | 33 | 53.2 | **<0.01** |
| Urban | 617 | 90.9 | 393 | 63.7 | 224 | 36.3 |  |
| *Missing* | *3* |  | *1* |  | *2* |  |  |
| **Intravenous opioid use** |  |  |  |  |  |  |  |
| Yes | 531 | 77.9 | 362 | 68.2 | 169 | 31.8 | **<0.01** |
| No | 151 | 22.1 | 61 | 40.4 | 90 | 59.6 |  |
| **Medication for opioid use disorder (MOUD) at delivery** |  |  |  |  |  |  |  |
| Yes | 542 | 79.5 | 332 | 61.3 | 210 | 38.7 | 0.42 |
| No | 140 | 20.5 | 91 | 65.0 | 49 | 35.0 |  |
| **Hepatitis C virus infection status<sup>e</sup>** |  |  |  |  |  |  |  |
| Current | 649 | 95.2 | 410 | 63.2 | 239 | 36.8 | **<0.01** |
| Probable | 33 | 4.8 | 13 | 39.4 | 20 | 60.6 |  |
| **Child Characteristics** |  |  |  |  |  |  |  |
| **Birth year** |  |  |  |  |  |  |  |
| 2014 | 93 | 13.6 | 53 | 57.0 | 40 | 43.0 | 0.76 |
| 2015 | 119 | 17.4 | 76 | 63.9 | 43 | 36.1 |  |
| 2016 | 104 | 15.2 | 64 | 61.5 | 40 | 38.5 |  |
| 2017 | 114 | 16.7 | 72 | 63.2 | 42 | 36.8 |  |
| 2018 | 96 | 14.1 | 59 | 61.5 | 37 | 38.5 |  |
| 2019 | 62 | 9.1 | 41 | 66.1 | 21 | 33.9 |  |
| 2020 | 67 | 9.8 | 38 | 56.7 | 29 | 43.3 |  |
| 2021 | 27 | 4.0 | 20 | 74.1 | 7 | 25.9 |  |
| **Sex** |  |  |  |  |  |  |  |
| Male | 359 | 52.8 | 227 | 63.2 | 132 | 36.8 | 0.51 |
| Female | 321 | 47.2 | 195 | 60.7 | 126 | 39.3 |  |
| *Missing* | *2* |  | *1* |  | *1* |  |  |
| **Small for gestational age<sup>f</sup>** |  |  |  |  |  |  |  |
| Yes | 187 | 28.1 | 115 | 61.5 | 72 | 38.5 | 0.76 |
| No | 478 | 71.9 | 300 | 62.8 | 178 | 37.2 |  |
| *Missing* | *17* |  | *8* |  | *9* |  |  |
| **Gestational age at birth** |  |  |  |  |  |  |  |
| Term (≥37 weeks) | 552 | 81.2 | 345 | 62.5 | 207 | 37.5 | 0.51 |
| Preterm (<37 weeks) | 128 | 18.8 | 76 | 59.4 | 52 | 40.6 |  |
| *Missing* | *2* |  | *2* |  | *0* |  |  |
| **Neonatal intensive care unit (NICU) admission** |  |  |  |  |  |  |  |
| Yes | 341 | 50.4 | 198 | 58.1 | 143 | 41.9 | **0.03** |
| No | 335 | 49.6 | 222 | 66.3 | 113 | 33.7 |  |
| *Missing* | *6* |  | *3* |  | *3* |  |  |
| **NICU admission among neonates 34 weeks or older (n=643)** |  |  |  |  |  |  |  |
| Yes | 306 | 48.0 | 179 | 58.5 | 127 | 41.5 | **0.05** |
| No | 332 | 52.0 | 219 | 66.0 | 113 | 34.0 |  |
| *Missing* | *5* |  | *2* |  | *3* |  |  |
| **Neonatal opioid withdrawal syndrome** |  |  |  |  |  |  |  |
| Yes | 543 | 84.6 | 331 | 61.0 | 212 | 39.0 | 0.14 |
| No | 99 | 15.4 | 68 | 68.7 | 31 | 31.3 |  |
| *Missing* | *40* |  | *24* |  | *16* |  |  |
| **Referrals to subspecialists<sup>g</sup>** |  |  |  |  |  |  |  |
| Yes | 579 | 84.9 | 382 | 66.0 | 197 | 34.0 | **<.01** |
| No | 103 | 15.1 | 41 | 39.8 | 62 | 60.2 |  |
| **Child discharged in care of from hospital** |  |  |  |  |  |  |  |
| Biological parent(s) | 502 | 77.6 | 300 | 59.8 | 202 | 40.2 | **0.01** |
| Other<sup>h</sup> | 145 | 22.4 | 103 | 71.0 | 42 | 29.0 |  |
| *Missing* | *35* |  | *20* |  | *15* |  |  |

<sup>a</sup>P-values were calculated from χ<sup>2</sup> tests.
<sup>b</sup>Other race includes American Indian or Alaskan Native, multiracial and unspecified other race.
<sup>c</sup>Other insurance includes unspecified health insurance types.
<sup>d</sup>Residence was determined based on Rural-Urban Commuting Area designation.
<sup>e</sup>Current HCV infection was defined as a positive nucleic acid test (NAT) for HCV RNA or an International Classification of Diseases, 10th Revision, Clinical Modification code for HCV infection during pregnancy or through 14 days postpartum. Probable infection was defined as a positive anti-HCV laboratory test during pregnancy or through 14 days postpartum in the absence of a NAT for HCV RNA.
<sup>f</sup>Small for gestational age was based on 2009-2010 natality data which corrects for likely errors in gestational age. United States Birth Weight Reference Corrected For Implausible Gestational Age Estimates \| Pediatrics \| American Academy of Pediatrics.
<sup>g</sup>Specialists include: Audiologist, Developmental specialist, Geneticist, Medical or surgical specialist, Neurologist, Occupational Therapist, Ophthalmologist, Pediatric cardiologist, Pediatric Infectious Disease Specialist, Physical Therapist, Speech Language Pathologist, Dentist, Ears Nose and Throat Specialist, and Gastroenterologist.
<sup>h</sup>Child was discharged in care of: other relatives, adoptive parent(s), state/child protective services, foster care, family friend, or another hospital.

**Supplementary Table 2.** Demographic and clinical characteristics by hepatitis C virus (HCV) infection status of children born to women with opioid use disorder and current^a^ HCV infection during pregnancy – MATernaL and Infant Clinical NetworK (MAT-LINK) (N=597^b^)

|  | Total |  | Hepatitis C virus infection |  | No Hepatitis C virus infection |  |
|  | n | % | n | % | n | % |
|---|---|---|---|---|---|---|
|  | 597 | 100 | 26 | 4.4 | 571 | 95.6 |
| **Maternal Characteristics** |  |  |  |  |  |  |
| **Age at delivery, in years** |  |  |  |  |  |  |
| <25 years | 93 | 15.6 | 0 | 0.0 | 93 | 100.0 |
| 25-34 years | 408 | 68.3 | 22 | 5.4 | 386 | 94.6 |
| >=35 years | 96 | 16.1 | 4 | 4.2 | 92 | 95.8 |
| **Delivery** |  |  |  |  |  |  |
| Vaginal | 382 | 64.4 | 20 | 5.2 | 362 | 94.8 |
| Caesarean | 211 | 35.6 | 6 | 2.8 | 205 | 97.2 |
| *Missing* | *4* |  | *0* |  | *4* |  |
| **Race** |  |  |  |  |  |  |
| Black or African American | 40 | 6.9 | 3 | 7.5 | 37 | 92.5 |
| White | 524 | 90 | 21 | 4.0 | 503 | 96.0 |
| Other race<sup>d</sup> | 18 | 3.1 | 1 | 5.6 | 17 | 94.4 |
| *Missing* | *15* |  | *1* |  | *14* |  |
| **Ethnicity** |  |  |  |  |  |  |
| Hispanic/Latinx | 78 | 13.2 | 8 | 10.3 | 70 | 89.7 |
| Non-Hispanic/Latinx | 515 | 86.8 | 18 | 3.5 | 497 | 96.5 |
| *Missing* | 4 |  | *0* |  | *4* |  |
| **Insurance status** |  |  |  |  |  |  |
| Public | 532 | 89.1 | 21 | 3.9 | 511 | 96.1 |
| Private | 48 | 8 | 3 | 6.3 | 45 | 93.8 |
| None, Other<sup>e</sup>, Not reported | 17 | 2.8 | 2 | 11.8 | 15 | 88.2 |
| **Residence<sup>f</sup>** |  |  |  |  |  |  |
| Rural | 33 | 5.6 | 1 | 3.0 | 32 | 97.0 |
| Urban | 561 | 94.4 | 24 | 4.3 | 537 | 95.7 |
| *Missing* | *3* |  | *1* |  | *2* |  |
| **Intravenous opioid use** |  |  |  |  |  |  |
| Yes | 496 | 83.1 | 20 | 4.0 | 476 | 96.0 |
| No | 101 | 16.9 | 6 | 5.9 | 95 | 94.1 |
| **Medication for opioid use disorder at delivery** |  |  |  |  |  |  |
| Yes | 469 | 78.6 | 21 | 4.5 | 448 | 95.5 |
| No | 128 | 21.4 | 5 | 3.9 | 123 | 96.1 |
| **Positive HIV test or HIV diagnostic code<sup>g</sup>** |  |  |  |  |  |  |
| Yes | 16 | 2.7 | 2 | 12.5 | 14 | 87.5 |
| No | 581 | 97.3 | 24 | 4.1 | 557 | 95.9 |
| **HCV Viral Load, IU/mL<sup>h</sup> (n=532)** |  |  |  |  |  |  |
| Undetectable/<Limit of Quantification (LOQ) | 110 | 26.4 | 0 | 0.0 | 110 | 100.0 |
| LOQ – 200,000 | 88 | 21.1 | 1 | 1.1 | 87 | 98.9 |
| >200,000 | 219 | 52.5 | 14 | 6.4 | 205 | 93.6 |
| *Missing* | *115* |  | *6* |  | *109* |  |
| **Days prior to delivery of HCV viral load detection<br>(Median, interquartile range [IQR])** | 50 | 2.0-136.0 | 78 | 1.0-179.0 | 49 | 2.0-130.0 |
| **Child Characteristics** |  |  |  |  |  |  |
| Age initial testing in months was performed (Median, IQR) | 4.6 | 2.7-12.2 | 6.1 | 2.9-18.0 | 4.6 | 2.7-12.2 |
| **Sex** |  |  |  |  |  |  |
| Male | 311 | 52.3 | 12 | 3.9 | 299 | 96.1 |
| Female | 284 | 47.7 | 14 | 4.9 | 270 | 95.1 |
| *Missing* | *2* |  | *0* |  | *2* |  |
| **Small for gestational age<sup>i</sup>** |  |  |  |  |  |  |
| Yes | 152 | 25.9 | 5 | 3.3 | 147 | 96.7 |
| No | 435 | 74.1 | 20 | 4.6 | 415 | 95.4 |
| *Missing* | *10* |  | *1* |  | *9* |  |
| **Gestational age at birth** |  |  |  |  |  |  |
| Term (≥37 weeks) | 497 | 83.4 | 22 | 4.4 | 475 | 95.6 |
| Preterm (<37 weeks) | 95 | 15.9 | 4 | 4.2 | 95 | 100.0 |
| *Missing* | *1* |  | *0* |  | *1* |  |
| **Neonatal intensive care unit (NICU) admission** |  |  |  |  |  |  |
| Yes | 253 | 42.5 | 11 | 4.3 | 242 | 95.7 |
| No | 342 | 57.5 | 15 | 4.4 | 327 | 95.6 |
| *Missing* | *2* |  | 0 |  | *2* |  |
| **NICU admission among neonates 34 weeks or older (n=572)** |  |  |  |  |  |  |
| Yes | 231 | 40.5 | 11 | 4.8 | 220 | 95.2 |
| No | 340 | 59.5 | 15 | 4.4 | 325 | 95.6 |
| *Missing* | *1* |  | 0 |  | *1* |  |
| **Neonatal opioid withdrawal syndrome** |  |  |  |  |  |  |
| Yes | 471 | 82.9 | 20 | 4.2 | 451 | 95.8 |
| No | 97 | 17.1 | 5 | 5.2 | 92 | 94.8 |
| *Missing* | *29* |  | 1 |  | *28* |  |
| **Referral to subspecialists<sup>j</sup>** |  |  |  |  |  |  |
| Yes | 476 | 79.7 | 25 | 5.3 | 451 | 94.7 |
| No | 121 | 20.3 | 1 | 0.8 | 120 | 99.2 |

<sup>a</sup>Current HCV infection was defined as a positive nucleic acid test (NAT) for HCV RNA or an International Classification of Diseases, 10th Revision, Clinical Modification code for HCV infection during pregnancy or through 14 days postpartum.
<sup>b</sup>91 children who were tested for HCV infection were removed from the denominator due to the following: 10 children had Current Procedural Terminology and Healthcare Common Procedure Coding System Codes for HCV testing (G0472, 87902, 87522, 86803) and no lab results available; 81 children were tested earlier than recommended.
<sup>c</sup>P-values were calculated from χ<sup>2</sup> test or Fisher’s exact test for categorical variables, and Wilcoxon rank-sum test for continuous variables.
<sup>d</sup>Other race includes American Indian or Alaskan Native, multiracial and unspecified other race.
<sup>e</sup>Other insurance includes unspecified health insurance types.
<sup>f</sup>Residence was determined based on Rural-Urban Commuting Area designation.
<sup>g</sup>Reactive/positive antibody/antigen or nucleic acid amplification HIV test or a recorded diagnostic code of HIV during pregnancy. International Classification of Diseases, 10<sup>th</sup> Revision, Clinical Modification values B20\* and O98.7\*.
<sup>h</sup>Viral load was reported for the most recent quantitative test before delivery or, if no viral load testing was performed prior to delivery, the result closest to delivery up to two weeks postpartum. Limits of quantification varied by assay and included 12 and 15 IU/L. Limited to a subset of clinical sites reporting these data (n=532).
<sup>i</sup>Small for gestational age was based on 2009-2010 natality data which corrects for likely errors in gestational age. United States Birth Weight Reference Corrected For Implausible Gestational Age Estimates | Pediatrics | American Academy of Pediatrics.
<sup>j</sup>Specialists include: Audiologist, Developmental Specialist, Geneticist, Medical or Surgical Specialist, Neurologist, Occupational Therapist, Ophthalmologist, Pediatric Cardiologist, Pediatric Infectious Disease Specialist, Physical Therapist, Speech Language Pathologist, Dentist, Ear Nose and Throat Specialist, and Gastroenterologist.

## Notes

### Competing Interest Statement

The authors have declared no competing interest.

### Author Declarations

This activity was reviewed by CDC and conducted consistent with applicable federal law and policy (45 CFR part 46.102.l.2; 21 CFR part 56; 42 USC 241.d; 5 USC 552a; 44 USC 3501 et seq). It was deemed public health surveillance and exempt from IRB.

## REFERENCES

1. Ko JY, Haight SC, Schillie SF et al. National Trends in Hepatitis C Infection by Opioid Use Disorder Status Among Pregnant Women at Delivery Hospitalization — United States, 2000–2015. MMWR Morb Mortal Wkly Rep 2019;68:833–838. 10.15585/mmwr.mm6839a1.

2. Prasad M, Saade GR, Clifton RG et al. Risk Factors for Perinatal Transmission of Hepatitis C Virus. Obstet Gynecol 2023;142:449–456. 10.1097/aog.0000000000005306.

3. Resti M, Azzari C, Galli L et al. Maternal Drug Use Is a Preeminent Risk Factor for Mother-to- Child Hepatitis C Virus Transmission: Results from a Multicenter Study of 1372 Mother-Infant Pairs. J Infect Dis 2002;185:567–572. 10.1086/339013.

4. Cacoub P, Comarmond C, Domont F, et al. Extrahepatic manifestations of chronic hepatitis C virus infection. Ther Adv Infect Dis 2016;3(1):3–14. 10.1177/2049936115585942.

5. Panagiotakopoulos L, Sandul AL, Conners EE et al. CDC Recommendations for Hepatitis C Testing Among Perinatally Exposed Infants and Children — United States, 2023. MMWR Recomm Rep 2023;72(4):1–19. 10.15585/mmwr.rr7204a1.

6. Woodworth KR, Distler S, Chang DJ et al. Hepatitis C Virus Testing Among Perinatally Exposed Children: 2018 to 2020. Pediatrics 2024;154(6):e2024067261. 10.1542/peds.2024-067261.

7. Lopata SM, McNeer E, Dudley JA et al. Hepatitis C Testing Among Perinatally Exposed Infants. Pediatrics 2020;145(3):e20192482. 10.1542/peds.2019-2482.

8. Miele K, Kim SY, Jones R et al. Medication for Opioid Use Disorder During Pregnancy - Maternal and Infant Network to Understand Outcomes Associated with Use of Medication for Opioid Use Disorder During Pregnancy (MAT-LINK), 2014-2021. MMWR Surveill Summ 2023;72:1–14. 10.15585/mmwr.ss7203a1.

9. Gosdin L, Miele K, Kim SY et al. Prenatal Testing and Postpartum Treatment for Hepatitis C Virus Among Women with Opioid Use Disorder. Pregnancy 2026;2:e70382. 10.1002/pmf2.70382.

10. Stoneburner A, Chestnut JF, Lucas R et al. Nowhere to Go: Maternity Care Deserts Across the US. March of Dimes 2026. Accessed 9 September 2026. https://www.marchofdimes.org/maternity-care-deserts-report.

11. Sandoval GJ, Saade GR, Hughes BL et al. Prediction of Hepatitis C Virus Perinatal Transmission in Pregnant Individuals With Hepatitis C Virus Infection. Obstet Gynecol 2025;145:449–452. 10.1097/AOG.0000000000005872.

